# Understanding and prioritizing modifiable factors influencing adolescent nutritional health during rural-to-urban migration: A qualitative study guided by the 6SQuID framework to inform intervention development

**DOI:** 10.64898/2026.12.04.26369653

**Authors:** Bekam Yambo Jofa, Anteneh Fikrie, Divya Sivaramakrishnan, Melkamu Berhane, Jeremy Hilton, Wako Golicha, Matjaz Vidmar, Elfneh Bariso, Gelgelo Wodessa, Rahma Ali, Mubarek Abera, Andrew James Williams

**Affiliations:** School of Public Health, Institute of Health, Bule Hora University, Bule Hora, Ethiopia; Scottish Collaboration for Public Health Research and Policy, School of Health in Social Science, University of Edinburgh, Edinburgh, UK; Department of Pediatrics and Child Health, Jimma University, Jimma, Ethiopia; Department of Population and family Health, Jimma University, Jimma, Ethiopia; School of Engineering, University of Edinburgh, Edinburgh, UK; School of Social Work, Education and Teacher Education, Canterbury Christ Church University, Canterbury, UK; Department of Psychiatry, Faculty of Medical Science, Jimma University, Jimma, Ethiopia

**Keywords:** Rural-to-urban migration, adolescent nutrition, nutritional health, school adolescents, Ethiopia

## Abstract

**Introduction:** Adolescence is a critical period of rapid growth and development with increased nutritional requirements. Although all adolescents are susceptible to nutritional vulnerability, those migrating from rural to urban settings may face additional challenges that influence their dietary behaviors and nutritional status. However, the factors shaping the dietary behaviors of adolescents migrating from rural to urban settings in Ethiopia remain under-researched. This study therefore provides a comprehensive exploration of the individual, social, environmental and structural factors shaping the nutritional health and well-being of rural to urban migrant adolescents in Ethiopia.

**Methods:** Guided by the Six Steps in Quality Intervention Development (6SQuID) framework, we conducted participatory Systems Mapping (PSM) workshops with rural to urban migrant adolescents, parents of adolescents, and relevant stakeholders, complemented by narrative story with migrant adolescents, in Bule Hora and Jimma Towns, Ethiopia. Participants were selected by using purposive sampling to ensure a diverse range of perspectives and experiences. Data were collected through three rounds of participatory workshop (migrating adolescents, parents and stakeholders) and self-report of narrative storytelling with migrant adolescents. The collected data were analyzed through reflexive thematic analysis (RTA), guided by the six-phase framework developed by Braun and Clarke.

**Results:** From the three participatory workshops involving 82 participants and 18 self-reported narrative stories, five major themes and 17 subthemes emerged. These included: (1) **structural and socioeconomic drivers of migration** including poverty, food insecurity, educational aspirations, and family-related challenges; (2) **disruption of social support systems**, characterized by weakened parental supervision, peer influence, and dependence on informal support networks; (3) **behavioral vulnerabilities and exposure to urban social risks**, including substance use, risky sexual behaviors and gambling; (4) **precarious living conditions and dietary challenges**, reflected by unsafe housing, food insecurity, meal skipping, low dietary diversity, reliance on street foods, and the double burden of under nutrition and overweight; and (5) **competing educational- and livelihood demands**, whereby balancing schooling with income-generating activities compromises food security, healthy food choice, healthy eating, adequate rest, and overall well-being.

**Conclusion:** The nutritional health and well-being of rural-to-urban migrant adolescents are shaped by a complex interplay of structural, socioeconomic, sociocultural, behavioral, and environmental factors. Addressing these multifaceted challenges requires a comprehensive multi-sectorial approach that integrates school and community-based interventions including nutrition support, behavioral change interventions, social protection mechanisms, psychosocial services, life-skills education, and the promotion of safe and supportive living environments.

## Introduction

Adolescence (10-19 years) is a critical stage characterized by rapid physical, cognitive, and psychosocial development and increased nutritional requirements (1). With approximately 90% of the world’s adolescents living in low- and middle-income countries (LMICs), investing in their health and nutrition is essential for achieving sustainable development and breaking intergenerational cycles of poverty and ill health (1–4). As a nutrition-sensitive period, adequate and healthy diets are essential for supporting growth, puberty, development, immune function, and cardiovascular health, while also shaping long-term health trajectories (5–7)

Optimal nutrition during adolescence requires access to adequate, balanced, diverse, and culturally appropriate diets that protect against all forms of malnutrition (8). Increased nutrient requirements during this period make adolescents particularly vulnerable to the consequences of inadequate nutrition, which can include impaired physical and mental development, poor school performance, weakened immune function, and increased risk of chronic diseases later in life (9, 10). Ensuring appropriate nutrition during adolescence is therefore critical not only for immediate health and well-being but also for lifelong health and resilience (5, 6).

Adolescents in Ethiopia face substantial nutritional challenges, including micronutrient deficiencies, low dietary diversity, and frequent consumption of unhealthy foods, underscoring the need for contextually relevant interventions to improve adolescent nutrition and health (11, 12). These challenges may be further compounded by rural-to-urban migration, which is often driven by limited access to secondary and tertiary education in rural areas and represents a major transition in adolescents’ social, economic, and food environments(13–15). Following migration, adolescents may experience separation from family support, economic pressures, changes in food availability and dietary practices, and increased exposure to unhealthy food environments, making their nutritional health and well-being increasingly complex and context-dependent (13, 16, 17). However, the interacting factors shaping the nutritional experiences of educational migrant adolescents in Ethiopia remain poorly understood. Understanding these interconnected determinants from the perspectives of adolescents and relevant stakeholders is therefore essential for developing contextually appropriate and adaptive interventions to improve the nutritional health and well-being of rural-to-urban migrant adolescents. This study, therefore, adopts a systems-oriented methodology. By integrating qualitative data from workshops with diverse stakeholders and the narratives of adolescent themselves, this study seeks to contribute to a deeper understanding of the complexities surrounding adolescent nutrition in the context of migration and education.

## Methodology

### Study area and period

The study was conducted in Bule Hora and Jimma towns, Ethiopia in September and October 2025. Bule Hora town is in the West Guji Zone, southern Ethiopia, 467 kilometers from Addis Ababa and it is the largest town in the zone. There are two secondary schools, three private and two government colleges and one University in the town. Jimma town is in the southwestern part of the country, 350km away from the capital Addis Ababa. There is one public university (Jimma University), Public Teachers Training College, several private colleagues, and about 50 public and private schools (of which about 12 are high schools) in the town.

### Research design

Guided by the Six Steps in Quality Intervention Development (6SQuID) framework, a Participatory Systems Mapping (PSM) workshop (18, 19) was conducted in Bule Hora and Jimma to visualize, explore and analyze the complex system of challenges contributing to the nutritional health of rural to urban migrating adolescents. These sessions engaged a diverse group of stakeholders, including adolescents and their parents, to collaboratively map the factors influencing nutritional health and wellbeing of migrant school adolescents. In addition to workshops, a narrative inquiry was used to explore how adolescents create meaning in their nutritional health through storytelling and personal narratives (20). These methods were selected to map the multiple perspectives and motivations of stakeholders, and the extended social and physical systems concerning the nutritional health of adolescents migrated from rural to urban areas in Ethiopia. Subsequently, systems mapping and narrative enquiry approaches were used to identify key modifiable components of the system that could serve as a leverage points for the development and implementation of targeted interventions.

### Researcher characteristics and reflexivity

Six senior lecturers from Bule Hora and Jimma Universities, each holding a Master’s degree led the workshop facilitation. The research team, including Dr. Andrew Williams and Dr. Divya Sivaramakrishnan, provided extensive expertise in system mapping and intervention development with rigorous training in qualitative and participatory research methods. To maintain neutrality and minimize power imbalances, we entered the study without any prior relationships with participants and built rapport through full transparency regarding our backgrounds, motivations, and research goals.

Recognizing that our academic backgrounds could affect data interpretation, we maintained rigorous reflexivity throughout the study. By documenting our perspectives, engaging in reflexive journaling, and conducting debriefing sessions frequently, we challenged our personal assumptions and held one another accountable. This helped us stay honest with the data and ensured that our final analysis truly centered on the participants’ experiences and stories rather than our own professional perspectives.

### Sample size and sampling technique

A purposive sampling strategy was used to select participants to ensure a diverse range of perspectives, across the system. Participants were invited based on their exposure to migration, lived experience, and their perceived influence within the systems that shape the nutritional health of adolescents who migrate from rural to urban. A total of 82 participants (adolescents, parents and stakeholders) participated in the PSM workshops and 18 migrant adolescent students for the narrative enquiry. The stakeholders comprised representatives from zonal and district health, and youth, and agricultural offices, alongside secondary school teachers.

### Data collection

The primary data collection instruments included semi-structured guides for the workshops and storytelling prompts used to facilitate the approximately three-hour sessions and self-reported narrative development. Data collection, particularly the workshop sessions, was guided by the first three stages of the 6SQuID framework (21). Stage 1 focused on defining and understanding the factors surrounding the nutritional health of adolescents migrating from rural to urban areas. Stage 2 explored the interconnected and potentially modifiable factors contributing to these challenges, while Stage 3 examined potential mechanisms of change and opportunities for intervention. The participatory workshops were conducted sequentially: initially with institutional stakeholders, followed by rural to urban migrant adolescents, and concluding with parents. The workshops were designed to move participants from individual insights to a shared (systemic) view. The research team facilitated collaborative workshops where participants worked together to draw complex rich diagram of theory of change. Using colorful maps and physical markers, participants collectively identified how everyday challenges interact to shape adolescent well-being. During the workshops, a series of steps were followed to get detailed and informative data from the participants regarding situations surrounding nutritional health of rural to urban migrant adolescents.

In the first stage, after explaining the purpose and aim of the workshop and obtaining informed consent to participate in the study, the participants were divided into three small groups, each comprising four to five members. Each group was given a large A1-sized sheet of paper and markers of different colors. By using Dahlgren and Whiteheads Social Determinants of Health model (22) each group sketched rich pictures of adolescents who migrate from rural to urban areas (23, 24). They drew a picture with an adolescent at the centre and then added detail around them to describe their situation and the contextual, settings and interactions. These maps included socio-demographics of young people who migrate, their behaviour compared to their non-migrant peers, social and community networks, their living and working conditions and how the society view them. Then, participants were asked to highlight critical parts of the picture. Each group reviewed their rich picture and underlined any parts of the picture that they saw as related to nutritional health. They also circled around parts of the picture that they felt can be modified, especially by an external intervention. In addition, the multiple perspectives of nutritional health were discussed. The facilitators clarified the definition of nutritional health by utilizing the analogy of symptoms (subjective experiences felt by the adolescents) and signs (objective observations witnessed by others) to demonstrate how to map malnutrition from multiple perspectives. The participants then discussed and noted different signs and symptoms of malnutrition on separate sheet of large white paper.

In the second step, the participants were asked to draw the connections between the two diagrams. Specifically, they connected the modifiable factors from the first picture with signs and symptoms of malnutrition they mentioned on the second picture. This was to highlight how the experiences of migrants increase the risk of poorer nutrition and the linkages/dependences between factors.

In the third step, each group presented their work. The facilitators wrote down each pathway/factor mentioned by each group. After each group completed their presentation, the facilitators gave the participants an opportunity to vote for pathways they believed would make the biggest difference (improving circumstances for most young people). Each person got 5 votes. Then the facilitators reported back the results of the vote and prioritized pathways. Finally, all the materials were collected, and the team translated the collected data into English.

The second data collection method was storytelling. Eighteen school adolescents (who were not part of the workshop) were invited to write their personal stories, paying particular attention to their experience of migration and all nutrition-related information. They were given a period of two weeks to write their personal stories. This mode of data collection was offered in recognition of the sensitivity of some of the experiences of migrant adolescents which may not be disclosed within a workshop environment. The written stories were collected and translated into English.

### Data quality control

To ensure data quality, the principal investigators provided training to the data collectors at each study site (Jimma and Bule Hora) before data collection commenced. Additionally, a systematic translation and verification process was employed. The qualitative data, originally collected in Afan Oromo, were translated into English and cross-checked by bilingual research team members to maintain linguistic and conceptual equivalence. Moreover, a multi-investigator approach was used during the analysis phase. Transcripts and written narratives were reviewed by multiple team members, and any differences were discussed and resolved to reduce individual bias and strengthen the trustworthiness of the findings.

### Data Analysis

Data from the three participatory workshops involving adolescents, parents, and stakeholders were analyzed using Reflexive Thematic Analysis (RTA), guided by Braun and Clarke’s six-phase framework (25). This was integrated with a comparative analytical approach to identify convergent and divergent perspectives across the three groups of participants. The coding was conducted first within each group separately and then across the entire dataset to enable development of cross-cutting and group-specific themes.

The 18 narrative stories provided a rich account of childhood environments, educational trajectories, nutritional experiences, socioeconomic challenges, migration to urban settings, and psychosocial adaptation among Ethiopian youth. Using a reflexive thematic analysis approach, the stories were coded inductively, generating cross-cutting themes that reflect shared experiences while preserving individual differences.

Data from both sources were triangulated to yield a comprehensive analysis. Systemic insights gathered during workshops were systematically compared, triangulated and synthesized with the individual lived experiences articulated in the adolescent narratives. This process enabled the identification of convergent themes, mapping nutritional health challenges across both structural perspectives and personal experiences.

## Results

### Characteristics of the study participants

The study included 100 participants, comprising 82 workshop participants (27 adolescents, 27 parents, and 28 stakeholders) and 18 adolescents who provided narrative stories.

**Table 1:** Profile of participants in the workshop and narrative stories at Bule Hora and Jimma, Ethiopia, 2026

| **Participants** | **Type of data collection** | **Sex** | **Setting** |  | **Total** |
|  |  |  | **Jimma** | **Bule Hora** |  |
|---|---|---|---|---|---|
| Stakeholders | Workshop | Male | 7 | 7 | 14 |
|  |  | Female | 9 | 5 | 14 |
| Parents | Workshop | Male | 1 | 7 | 8 |
|  |  | Female | 14 | 5 | 19 |
| Adolescents | Workshop | Male | 4 | 6 | 10 |
|  |  | Female | 11 | 6 | 17 |
|  | Storytelling | Male | 2 | 5 | 7 |
|  |  | Female | 5 | 6 | 11 |

In this study, five themes and 17 subthemes were identified and are presented as follows. The findings are also summarized in figure 1 (Fig. 1).

**Figure 1:**
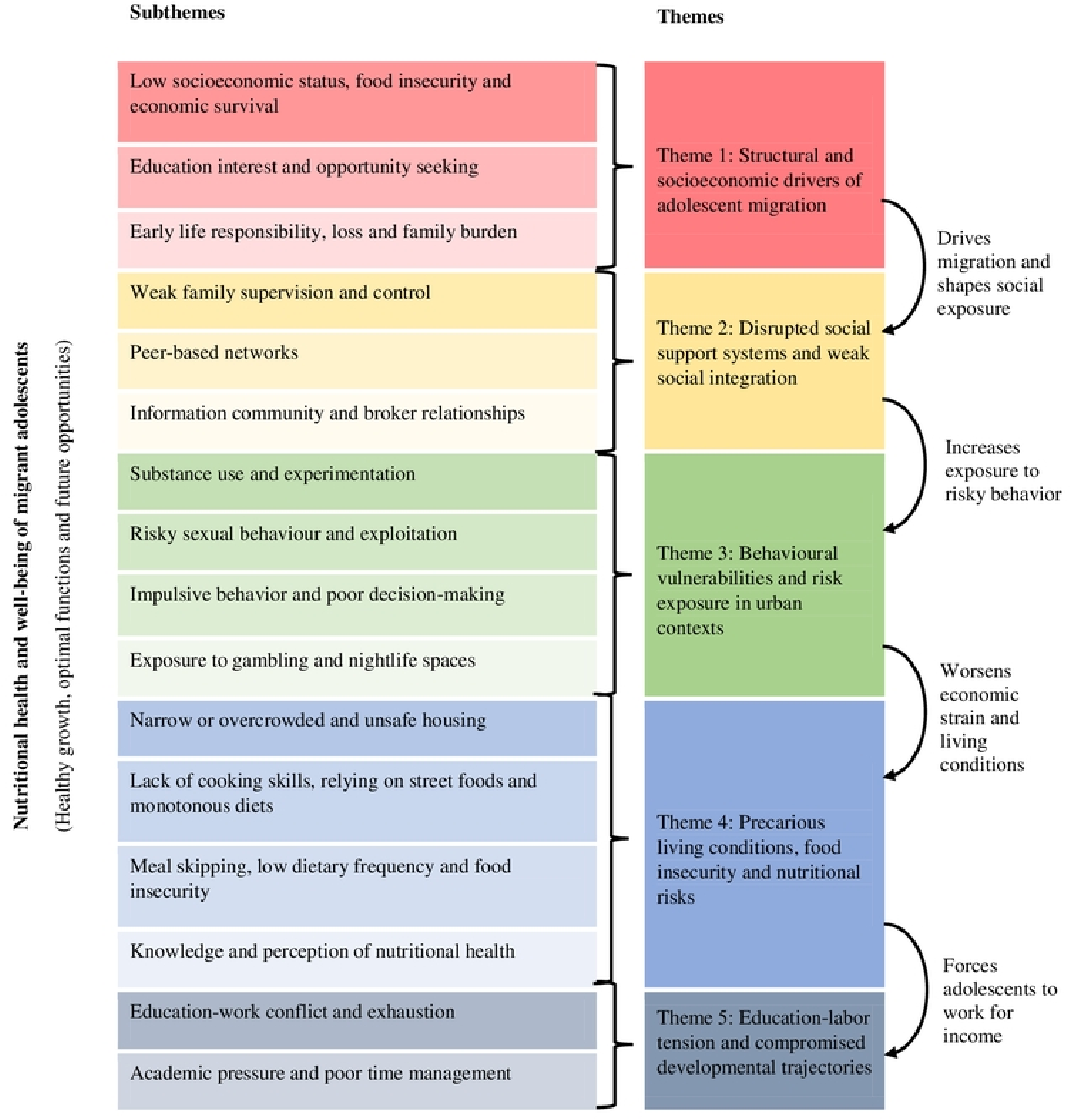
Thematic framework illustrating interrelated factors influencing the nutritional health and well-being of adolescents migrating from rural to urban areas for education in Ethiopia.

#### Theme 1: Structural and socioeconomic drivers of adolescent migration

##### Subtheme 1.1: Low socioeconomic status, food insecurity and economic survival

Across the workshops, participants consistently described migrating adolescents as predominantly coming from low-income agrarian households that depend on subsistence farming and livestock production. Participants explained that most household livelihoods depended on rainfall, leaving families vulnerable to drought, poor harvests, and seasonal changes in agricultural production. They described how these challenges contributed to ongoing financial difficulties and food insecurity, making it difficult for households to meet their basic needs. Adolescents and other participants further highlighted that limited household income placed additional financial pressure on young people and contributed to their decision to migrate from rural areas to urban centers in search of educational and economic opportunities. Thus, rural poverty, limited opportunities, and persistent food insecurity emerged across the workshops and some narratives as important contextual factors shaping adolescents’ migration experiences.

> *“My family had very limited sources of income; one of the few ways we earned money was by selling ensete ventricosum (false banana). Even with all our efforts, the money we earned was never enough to cover our basic needs.”* Female adolescent from Bule Hora.

##### Subtheme 1.2: Educational interest/aspirations and opportunity seeking

Participant adolescents described strong educational interests and aspirations. However, limited access to secondary and higher-level educational institutions, often left adolescents with few options: staying out of school or migrating away from their families and communities to pursue education in urban settings. Participants explained that this transition exposed them to an unfamiliar social and living environment, where they had to navigate new experiences with limited parental support. The migration process introduced a range of challenges, including the emotional burden of separation, the financial strain of independent living, and the risk of navigating an unfamiliar social landscape without parental guidance. Consequently, the pursuit of education was described as a challenging journey requiring significant sacrifices, in which rural adolescents often had to cope with separation from their families and communities in pursuit of educational opportunities.

> *“My dream/goal is to complete my education and become a doctor to serve my community. …The main reason I came to the city was because the secondary school was far from us.”* Male adolescent from Bule Hora

##### Subtheme 1.3: Early life responsibility, loss, and family burden

Another challenge experienced by adolescents in rural settings is the loss of parents at an early age and the responsibilities they have to take on as a result. After parental loss or limited family support, many adolescents take on adult responsibilities, including contributing to household income and caring for and supporting younger siblings, often while still pursuing their education. As a result, many adolescents begin to perceive educational migration not only as a way to pursue academic opportunities but also as a means of becoming self-reliant and securing a better future. However, although urban areas are often seen as places offering better opportunities, many adolescents find life after migration more challenging than they had initially expected. Many encounter financial hardship, limited social support, and demanding living conditions, making urban life both an opportunity for advancement and a source of new vulnerabilities.

> *“For seven years, my father’s health fluctuated; he would sometimes get sick and sometimes recover, requiring frequent trips to the hospital. My parents spent all of their savings on his medical care. While I was in the fifth grade, my father suddenly passed away. Of her [mother] seven children - six girls and one boy - the son she had relied on as the head of the household passed away in 2015”.* Female adolescent from Bule Hora.

> *“….my father passed away in 2019. The loss of my father left a heavy void in our household, compounded further by the death of my eldest brother during the Burji-Guji conflict [local conflict].”* Male adolescent from Bule Hora

#### Theme 2: Disrupted social support systems and weak social integration

##### Subtheme 2.1: Weak family supervision and control

Migration can disrupt established family structures and support system, leaving adolescents with reduced parental/familial support, oversight and guidance. Participants in the parents and stakeholders workshops particularly emphasized that the physical distance from home often results in a lack of consistent focus on the specific needs of the adolescents. As a result, families may struggle to grasp the daily challenges adolescents face in urban settings. Beyond financial supports, parents may also find it difficult to provide timely and context-specific advice or emotional support to help adolescents cope with challenges such as food insecurity or the stress of academic pressure. The absence of close support and monitoring increases adolescents’ vulnerability to risk-taking behaviors and this in turn limits emotional and practical support during a critical developmental period in adolescence. This circumstances may have further complicate adolescents’ adjustment to urban life, particularly by affecting their ability to cope with new social and environmental demands. It may contribute to emotional distress, social isolation, and difficulties in maintaining healthy relationships. Over time, these challenges may negatively affect adolescents’ capacity to adapt successfully to their new environment, as well as their psychosocial and nutritional wellbeing.

##### Subtheme 2.2: Peer-based networks

While living in urban settings with limited family support following migration, adolescents may become heavily dependent on their peers for social connection, support and survival. While, these relationships provide a sense of belonging and mutual support, they may also reinforce risk-taking behaviors and shared vulnerabilities. Parents and stakeholder also noted that adolescents actively seek peer relationship outside of home and school. They connect through leisure activities, specifically with school peers and those they watch and play football with. Consequently, they may connect with peers engaging in negative behaviours, spend their money irresponsibly on substances and lack sufficient money for basic needs, including food.

> *“By chance, I met a friend from our home village. He often used to take me out. Every evening, he would take me out. One day, he took me to a hotel, where he convinced me to spend the money my family had given me for uniform tailoring on drinks instead. As time went on, I realized he was getting me involved in many bad things…”.* Male adolescent from Jimma

##### Subtheme 2.3: Informal community and broker relationships

To survive and seek job opportunities, adolescents rely on informal community and brokers to navigate urban life and access opportunities. Such informal relationships are unstable and unreliable with no one taking responsibility and may expose adolescents to exploitation and misinformation, thereby exacerbating the challenges they face in urban areas. Brokers often give adolescents unrealistic expectations about how much they can earn in urban jobs while overlooking the high cost of living, leading adolescents to accept difficult jobs with wages that are not enough to meet their basic needs. The uncertain nature of these informal work arrangements and relationships can leave adolescents vulnerable to economic exploitation, affecting both their financial security and health. With limited bargaining power and few alternative options when looking for work or accessing services, adolescents may find it difficult to speak up against unfair treatment or seek help. As a result, some struggle to find stable work, earn enough income, and meet their basic needs. These difficulties can further affect their ability to access adequate food, maintain decent living conditions, and protect their overall well-being.

#### Theme 3: Behavioral vulnerabilities and risk exposure in urban contexts

##### Subtheme 3.1: Substance use and experimentation / trial

In this subtheme, participants explained how adolescents may become exposed to substance use after moving to urban areas. Throughout the workshops, participants repeatedly highlighted the vulnerability of migrant adolescents to substance use. This often happens due to curiosity or a desire to fit in with their new peer groups in urban settings. They may start as experimentation which gradually develops into more frequent and habitual use. Participants associated this behaviour with the greater freedom adolescents experience after migration, peer influence, reduced parental guidance and limited community supervision. They described that some adolescents spend their limited time and money in khat and shisha houses or bars which contributes to financial difficulties and limits their ability to meet basic needs, including adequate food. This can further increase their risk of food insecurity. They stated that some adolescents use the money they receive from their family to engage in harmful behaviors, specifically substance use. As a result, they lack enough money to afford a healthy diet, which in turn, makes them vulnerable to food insecurity and poor nutrition. Some of them drop out from school due to this addiction.

##### Subtheme 3.2: Risky sexual behavior and exploitation

Migration of adolescents to urban settings was mentioned as increasing thier vulnerability to risky sexual engagements, often due to economic hardship, peer pressure, and power imbalances. Some participants explained that some adolescents engage in transactional relationships to meet their basic needs which is more common among females. In the new urban environment, the need for support and acceptance were highlighted as increasing their exposure. On the other hand some adolescents are exposed due to limited awareness of sexual exploitation and its associated health risks. Furthermore, a lack of sexual health literacy and the influence of new, sometimes exploitative, social networks exacerbate the vulnerability of these adolescents. After leaving the familiar and closely connected communities of their rural homes, migrant adolescents often find themselves in urban environments with different social norms and expectations. The desire to be accepted by new peer groups may put them under pressure to adopt risky behaviours, which are sometimes seen as part of modern urban life or a way of gaining social acceptance. Overall, social pressures, financial difficulties, limited health literacy and peer influences may make adolescents vulnerable to engaging in sexual activities, potentially putting their health and overall well-being at risk.

##### Subtheme 3.3: Impulsive behavior and poor decision-making

Following migration from rural to urban areas, adolescents move from familiar, more structured rural settings to new, relatively less regulated urban environments. When faced with complex situations and challenges in these environments, they may find it difficult to make informed decisions without the guidance and support of someone who can help them understand the potential consequences of their choices. The absence of family control and follow up, combined with exposure to new opportunities and pressures, contribute to impulsive behaviors and poor decisions without a clear understanding of their possible long-term consequences. Without fully understanding the possible long-term implications of their actions, adolescents may make choices that expose them to further economic hardship, social marginalization and unhealthy lifestyles. Ultimately, these challenges may undermine the educational aspirations that initially motivated their migration.

##### Subtheme 3.4: Exposure to gambling and nightlife spaces

Migration to urban areas exposes adolescents to new social environments, including gambling venues, khat houses and nightlife spaces, which participants described as uncommon or absent in their rural communities. These spaces are described by participants as both socially attractive for young people offering a sense of belonging and potentially harmful because they expose adolescents to risky behaviors. Spending money on gambling and nightlife venues often leads adolescents to divert their limited income away from wholesome, nutritious food toward addictive habits. As a result, involvement in these social activities may contribute to financial difficulties, food insecurity and poor dietary practices, with potential consequences for adolescents’ nutritional health and overall wellbeing.

#### Theme 4: Precarious living conditions, food insecurity, and nutritional risks

##### Subtheme 4.1: Narrow or overcrowded and unsafe housing

Adolescents who migrate to urban settings for education are described as living in overcrowded and confined spaces, often sharing rooms with several others and having limited access to basic facilities and personal privacy. Such housing environments are characterized by poor sanitation, poor health, food insecurity and exposure to violence or exploitation which contributes to stress, disrupted sleep, and limited opportunities for safe and healthy daily routines. The adolescents typically choose to share these rooms to keep housing costs low. However, living with many peers can sometimes result in overcrowding which brings increased health risk, disrupts sleep, limits privacy, and causes general physical discomfort. Additionally, sharing limited resources, such as water and food, can also create shortages.

> “*Currently, I live with my three brothers, making us four in total, in a small rented house in this city*” Female adolescent from Bule Hora.

##### Subtheme 4.2: Lack of cooking skills, relying on street foods and monotonous diets

Limited nutrition knowledge and family support, together with economic challenges, urban life shifted adolescents’ eating behavior from home-prepared family meals toward easily available street foods that are often energy-dense but nutrient-poor, resulting in monotonous diets with low dietary quality and diversity. According to the participants, the lack of cooking skills, combined with the tiring and time-consuming nature of the food preparation, leads adolescents to rely on small, simple dishes that require minimal effort. They tend to prepare the same simplified meals daily, prioritizing ease of preparation over the inclusion of varied and healthy food groups. Additionally, they tend to rely on street foods, as well as low-nutrient processed convenience foods. This monotonous and repetitive eating pattern prevents them from obtaining a balanced diet, directly undermining their overall nutritional status and energy levels.

> “*In order to attend my secondary school, I had to return to my village once a week to take homemade bread, which is made of corn flour… I ate the corn bread for four years during my high school (grades 9-12). Undeniably, my high school time was very tough. There was no hot food; there was no milk to eat the bread* “Male adolescent from Jimma

> “*Most of the time, I eat corn porridge and kocho, because they are cheap…We eat the same cheap foods every day, and we do not get all the vitamins and minerals we need*”. Male adolescent from Bule Hora

##### Subtheme 4.3: Meal skipping, low dietary frequency, and food insecurity

The participants highlighted that due to financial constraints or irregular income, many adolescents skip meals or eat infrequently. When earnings are uncertain, food consumption becomes inconsistent, with some adolescents eating only once a day or relying on whatever is immediately affordable. Adolescents may prioritize other expenses such as rent, transportation, education-related costs, gambling, substances or peers over food, further increasing the likelihood of experiencing food insecurity. These factors can reduce their physical strength and productivity, leading to poor academic performance and compromised health.

> “*…I find life in the town to be quite challenging. I occasionally skip breakfast since I don’t have enough money. When there isn’t enough food at home, I might also skip meals during the day*.” Male adolescent from Jimma

##### Subtheme 4.4: Limited knowledge and perception of healthy diet and nutritional health

Participants explained that limited knowledge and awareness of healthy nutrition and misconceptions about food choices and nutritional health, could influence adolescents’ dietary behaviours. Due to this, they frequently encounter a stark reality characterized by a dual burden of malnutrition. Due to limited knowledge, some are exposed to low caloric intake, a lack of nutrient-rich foods, and often consume less nutritious options. Eventually, this leads to chronic hunger, weight loss, and a decline in overall well-being. At the same time, other adolescents living in similar urban environments may increasingly consume processed and unhealthy foods that are high in calories but low in essential nutrients. This may increase their risk of over-nutrition and overweight. They also highlighted how perceptions and attitudes towards body weight, particularly overweight and thinness, could shape food consumption patterns. Some adolescents avoid some foods due to their fear of excessive weight gain which may increase risk of under-nutrition. Conversely, others perceive being overweight or fat as a sign of good health and adequate nutrition, which could encourage excessive food consumption and unhealthy dietary practices.

#### Theme 5: Education-labor tension and compromised developmental trajectories

##### Subtheme 5.1: Education-work conflict and exhaustion

One of the major challenges experienced by adolescents following migration was the tension between pursuing education and engaging in income-generating activities. Due to economic pressure, some adolescents may engage in informal work, including agricultural labour, domestic work, and street vending, to cover housing, food, and other living expenses while continuing their education. This creates a conflict between immediate basic needs and longer-term educational aspirations, with important consequences for their nutritional health and well-being. Due to this tension, some adolescents are forced to attend evening classes after long working hours which leads to physical and mental exhaustion. Difficult daily jobs, inadequate rest, and disrupted sleep contribute to fatigue, reduced concentration, and limited participation in learning. The cumulative burden of work and study further affects adolescents’ nutritional health and overall well-being. It restricts their opportunities for social interaction, psychosocial development, and adequate recovery, potentially increasing their vulnerability to stress and social isolation.

##### Subtheme 5.2: Perceived academic pressures and burdens, and poor time management

Participants explained that perceived academic pressures and burdens, and difficulties in managing time could negatively influence adolescents’ dietary behaviors. Heavy academic workloads, examinations, and pressure to perform well in school often compete with time for preparing meal and eating, resulting in irregular meal patterns, skipping meals or relying on readily available but less nutritious foods. Some adolescents struggle to manage their time effectively, balancing studying, attending classes, and completing assignments with meal preparation and eating. These challenges in organizing their daily activities and prioritizing academic commitments, often leave them with insufficient time to prepare and eat meals regularly. Moreover, those who have other household responsibilities face additional time constraints to maintain regular meal schedules and prepare or access healthy foods. These challenges often become more difficult during examination periods, when increased study hours and pressure to achieve good academic results further disrupt their eating routines.

## Discussion

This study explored factors shaping the nutritional health of adolescents who migrate from rural to urban areas for education in Ethiopia. A range of factors were explored including structural and socioeconomic drivers of adolescent migration, disrupted social support systems and weak social integration, behavioral vulnerabilities and risk exposure in urban contexts, precarious living conditions and nutritional risks, and education-labor tension and compromised developmental trajectories

The structural and socioeconomic drivers identified in this study reflect systemic vulnerabilities that compel adolescent migration, a pattern consistently documented across low- and middle-income countries (LMIC). The emergence of educational aspirations as a significant push factor aligns with global UN evidence (26) and findings from LMICs (27, 28), suggesting that adolescent migration driven by a forward looking desire to access schooling and improve future economic prospects. Household food insecurity, poverty and low socioeconomic status, consistent with studies from southern Ethiopia (29) and the Dominican Republic (30), further confirm that adolescent migration is largely a survival response to structural deprivation rather than a voluntary choice. Additionally, early life responsibilities, family loss, and household burdens echoing findings from Addis Ababa where pursuit of independence and family shocks functioned as critical push factors (31), reveal that adolescents experiencing parental loss or premature caregiving roles face disproportionate migration pressures before they are equipped to navigate such transitions safely. Climate change may compound these vulnerabilities, as recurrent droughts and climate variability undermine agricultural activities and food security, potentially increasing distress driven migration among rural adolescents in Ethiopia (32). Taken together, these findings underscore the need for interventions that go beyond individual level approaches to address structural roots, including expanding educational access and strengthening household-level social protection.

The disruption of social support systems following rural-to-urban migration also emerged as an important challenge affecting the nutritional health of migrant adolescents. Separation from parents often reduce family supervision and expose the adolescents to the environment with less guidance on financial management, academic activities, making healthy food choices, and maintaining healthy behaviours. Similarly, studies from Ethiopia and other settings have also revealed that migration can weaken traditional family support structures, leaving adolescents with limited assistance in meal preparation, budgeting, and adapting to urban life (28, 33–37). Notably, living with parents has been shown to influence the quality of life of adolescents migrating for education (31), further emphasizing the importance of maintaining close family relationships and support during this transition (33).

The study also showed that peers can encourage unhealthy behaviours, such as substance use and excessive spending, leaving adolescents with fewer resources to meet their basic needs, including adequate nutrition. This is consistent with previous studies showing that peer influence plays an important role in shaping adolescents’ health behaviours and involvement in risky activities (38–40). The desire to be accepted by peers and the pressure to fit in may make adolescents more likely to engage in unhealthy and risk-taking behaviours, with negative consequences for their health and well-being (41, 42). Moreover, food choices among adolescent students are influenced not only by individual preferences but also by the desire to conform to peer norms and achieve social acceptance (43). Nevertheless, peers can also serve as positive agents for health promotion, and peer-led interventions have demonstrated effectiveness in improving health behaviours among adolescents (44, 45). Furthermore, dependence on informal community members and brokers to find accommodation and access support was reported to expose adolescents to exploitation and financial difficulties. Similar experiences have been reported among young migrants in Ethiopia and other African settings (36, 46–48). These findings point to the need for interventions that strengthen family relationships, encourage positive peer support, and establish reliable community-based support systems so that adolescents are less dependent on unregulated brokers and better protected from exploitation and unhealthy behaviours.

Behavioral vulnerabilities and exposure to urban risks emerged as important factors influencing the nutritional health and well-being of adolescents who migrated for education. Substance use and gambling were perceived to divert limited financial resources away from food and increase vulnerability to unhealthy lifestyles. This finding is consistent with evidence from Ethiopia and other LMICs (39, 49–54), where alcohol consumption, khat chewing, cigarette smoking, and gambling have been identified as important public health concerns among school adolescents. The greater freedom adolescents experience after migration, together with their limited cognitive maturity, financial management skills, parental supervision, and social support, may make them more vulnerable to engaging in these behaviours (55). Evidence from sub-Saharan Africa further identifies peer pressure, psychological distress, low socio-economic status, and inadequate life skills as important influences on substance use and gambling among adolescents (56–61). Importantly, these behaviours may extend beyond recreational choices and serve as maladaptive coping mechanisms for food insecurity, academic pressure, loneliness, and other psychological stresses (62, 63). However, substance use and gambling may further exacerbate nutritional vulnerability through impulsive spending, reduced food expenditure, unhealthy dietary practices, and disrupted sleep, while also contributing to adverse social, health, and academic outcomes (50, 64–68). This indicates that nutritional interventions among school adolescents must prioritize mitigation of behavioral risk factors and the integration of substance use prevention into the programs.

The findings further revealed that risky sexual practices, sexual exploitation, and poor decision-making negatively affected wellbeing and life trajectories of rural to urban migrant adolescents. The findings of this study indicate that rural-to-urban migrant adolescents may be vulnerable to risky sexual behaviours. These observations align with evidence from Addis Ababa and Harari (69–71), showing that rural-to-urban migration itself creates pathways for sexual exploitation and unsafe sexual practices as adolescents seek social acceptance, security, or economic survival. The increased autonomy associated with living independently in urban settings, together with weak social support, separation from family, limited parental supervision, and inadequate guidance, may further contribute to engagement in risky sexual behaviours among rural to urban migrant adolescents (72, 73). Furthermore, living in poverty places considerable pressure on adolescents, making it difficult for them to think beyond their immediate needs. As a result, some may prioritize short-term financial support over protecting their reproductive health and safety (69, 74). These findings related to behavioural vulnerabilities highlight the need for comprehensive, school and community-based interventions that integrate nutrition promotion with life-skills education, mental health and psychosocial support, substance use prevention, sexual and reproductive health services, and behavioural risk reduction to improve the health and well-being of rural-to-urban migrant adolescents.

Precarious living conditions, food insecurity, and poor dietary practices emerged as major challenges to the nutritional health and wellbeing of adolescents who migrated from rural to urban areas for education. The findings indicate that migrant adolescents experience overcrowded and unsafe housing conditions. Similar findings have been reported among vulnerable adolescents in LMIC, where poor housing and socioeconomic deprivation have been linked to adverse health outcomes (75, 76). Financial constraints and the need to live close to schools often compel migrant adolescents to rent accommodation in marginalized and insecure neighborhoods, exposing them to physical, psychosocial, and mental health challenges during the transition to independent living (45). Furthermore, poor housing conditions have been linked to noise disturbance, inadequate security, sleep disruption, and poorer academic performance among school adolescents (77, 78). These findings underscore the importance of strategies that ensure safe and affordable housing for rural to urban migrant adolescents as part of efforts to improve their health and well-being.

Street food consumption emerged as a major dietary factor influencing the nutritional health of rural to urban migrant adolescents. Similar findings from other low- and middle-income countries link frequent street food consumption among school adolescents with poor diet quality and adverse nutritional outcomes (79, 80). Its affordability, convenience, and social appeal may explain adolescents’ frequent reliance on these foods despite their often-limited nutritional value (81). However, frequent reliance on street foods has been linked to inadequate nutrient intake and an increased risk of malnutrition (80, 82). Furthermore, limited dietary diversity emerged as a critical nutritional challenge, with adolescents consuming monotonous diets dominated by staple foods and inadequate amounts of fruits, vegetables, and animal-source foods. Similar evidence from sub-Saharan Africa indicates that adolescents living in resource-constrained urban settings often fail to achieve minimum dietary diversity because of economic constraints and unhealthy food environments (83–85). Low socioeconomic status, limited nutrition knowledge, and limited access to affordable, safe, and nutritious foods further contribute to poor dietary diversity among school adolescents (43, 81, 83, 85, 86). Low dietary diversity is consequently recognized as an important indicator of poor diet quality and micronutrient deficiencies (82). Limited meal preparation skills further constrained adolescents’ ability to prepare nutritious meals, increasing their reliance on convenient ready-to-eat and street foods. This finding is consistent with evidence linking poor food literacy and cooking skills with unhealthy dietary patterns and lower consumption of nutritious foods (82, 87).

In addition, meal skipping emerged as a common coping strategy in response to financial constraints and irregular access to food. Similar findings have been reported among school adolescents in low- and middle-income countries, where poverty and limited access to affordable and nutritious foods frequently contribute to meal skipping (88–91). Evidence indicates that adolescents who skip meals are more likely to have inadequate nutrient intake, poorer overall diet quality, and reduced cognitive and physical performance (89, 92, 93). Moreover, adolescents’ knowledge and perception of nutritional health emerged as prominent factor influencing their dietary behaviours. This finding is supported with studies conducted among adolescents in different parts of Ethiopia, which identified gaps in nutrition knowledge and misconceptions about healthy eating among adolescents (17, 85, 94). The perception regarding body image is also supported by a study conducted in Addis Ababa, suggesting that body image concerns may encourage potentially harmful dietary practices (95). These findings highlight the role of adequate nutrition knowledge, positive perceptions of healthy body weight and supportive societal influences on body image in shaping adolescents food choices and nutrition behaviour. This underscores the need for adolescent focused nutrition education that addresses misconceptions about healthy eating, body weight and positive body image to promote informed dietary choices.

The simultaneous demands of schooling and income-generating work emerged as a defining structural tension in the lives of adolescent students, manifesting in school-work conflict, evening schooling with cumulative physical exhaustion, and limited academic engagement. These findings resonate with evidence from Ethiopia and sub-Saharan Africa documenting how the competing pressures of education and labor undermine adolescent health, academic performance, and wellbeing (96, 97). Economic vulnerability and the challenges of settling into urban areas frequently compel adolescents to combine education with labor, thereby increasing stress and reducing opportunities for adequate rest, healthy eating, and learning. School adolescents may prioritize survival and income generation over learning, healthy eating, rest, and social participation, thereby compromising both their immediate wellbeing and long-term developmental trajectories (98, 99). Mentorship and counseling services, flexible academic arrangements, and social protection mechanisms targeting rural to urban migrant adolescents may help reduce the education-labor conflict and enhance educational engagement, healthy behaviors, and future opportunities.

These findings call for longitudinal, migration-disaggregated research to track changes in dietary adequacy and behavioural risks as adolescents transition from rural to urban schooling contexts, as existing Ethiopian evidence rarely distinguishes migrant from non-migrant urban adolescents (11). Interventions should move beyond generic school-based nutrition education to address migrant adolescents’ housing, financial constraints, and disrupted social-support systems through participatory and contextually appropriate approaches. At the policy and practice levels, national nutrition, adolescent health, education, and social protection strategies should explicitly recognize internal student migrants as a potentially vulnerable subgroup and promote coordinated support for their nutritional health, safety, psychosocial well-being, and healthy development.

A key strength of this study was the inclusion of participants from different background and perspectives including adolescents, parents and relevant stakeholders. This diversity of participants enabled the study to capture a broad range of experiences and perspectives and enhanced the depth and richness of the findings. Using participatory qualitative methods, specifically storytelling and workshops, helped capture and triangulate experiences from different perspectives. Anonymous storytelling, in particular, gave adolescents a safe space to share sensitive experiences more freely and openly. However, some responses may have been affected by recall bias or social desirability bias.

## Conclusion

The nutritional health and well-being of rural to urban migrant adolescents are shaped by an interconnected set of structural and contextual vulnerabilities that extend beyond individual behaviors. Structural and socioeconomic inequalities, including poverty, food insecurity and limited educational opportunities, drive adolescents to migrate from rural to urban areas in search of better prospects. However, migration also places adolescents in unfamiliar environments where disrupted social support, precarious living conditions, behavioural vulnerabilities, and the competing demands of education and income generation interact to create multiple and overlapping challenges. Overall, the findings indicate that the challenges faced by migrant adolescents are not isolated issues but part of broader system of social and structural disadvantage that shapes everyday life after migration. Addressing these challenges therefore requires moving beyond individual focused approaches toward comprehensive, integrated and mult-sectoral strategies that strengthen social protection, improve living conditions, and support healthy development across multiple domains. Specifically, school and community based strategies that integrate nutrition support, behavioural change interventions, psychosocial services, and life skills education with existing adolescent health and education platforms are essential to reduce vulnerability and promote health development.

## Acknowledgments

We are deeply grateful to the University of Edinburgh, Jimma University, and Bule Hora University for their institutional cooperation, support, and facilitation throughout the study. Our sincere appreciation also goes to the adolescent participants, their parents and guardians, and the various stakeholders and representatives from relevant offices and institutions for their valuable time, cooperation, and contributions to the successful completion of this study.

## Availability of data and materials

The datasets used and analyzed during the current study are available from the corresponding author upon reasonable request.

## Author Contributions

**BYJ and AF:** Conceptualization, writing-original draft, review and editing, investigation, data collection and data analysis. **DS, MB, JH, WG, MV and EB:** Conceptualization, investigation, critical review, feedback, and writing-review and editing. **GW and RA:** Conceptualization, investigation and data collection. **MA and AJW:** Conceptualization, methodology, critical review, feedback, project administration, overall supervision, and writing-review and editing. All authors reviewed and approved the final manuscript.

## Ethical Considerations

Ethical approval for the study was obtained from the School of Health in Social Science Research Ethics Committee of the University of Edinburgh (Ref. No. 24-25NUST010), the Institutional Review Board of Jimma University (Ref. No. JUIH/IRB/238/25), and the Institutional Research Ethics Review Committee of Bule Hora University (Ref. No. BHU/DRPED/151/2017). All participants provided written informed consent, and data extracted from the visual maps were anonymized to protect participants’ identities. For participants under 18 years of age, both participant assent and parental consent were obtained.

